# Primary and community care service use and hospitalisation among people with dementia in England and Wales in the last three months of life: a mixed-methods secondary analysis

**DOI:** 10.64898/2026.12.15.26370438

**Authors:** Rebecca DeBruyn, Joanna M Davies, Lesley E Williamson, Thomas Curtis, Anna E Bone, Andy Bradshaw, Fliss E M Murtagh, Katherine E Sleeman, Therese Johansson

**Author notes:** Joint senior authors (Katherine E Sleeman, Therese Johansson). Corresponding author: Therese Johansson.

## Abstract

**Background:** Hospitalisations among people with dementia are common towards the end of life, and may be both avoidable and inconsistent with care preferences. Primary and community care services can support people with dementia in their preferred place of care, at home or in a care home, until death, but how use of these services relates to hospitalisation remains poorly understood. This study investigated the relationship between community-based care services and hospitalisation in the last three months of life among people with dementia.

**Methods:** Mixed-methods secondary analysis of data from a nationally representative mortality follow-back survey conducted in England and Wales. Associations between service use and hospitalisation, with subgroup analyses by residence type (home, care home), were estimated using modified Poisson regression modelling. Free-text responses were analysed using inductive framework analysis. Findings were integrated using a joint display method.

**Results:** Of 339 decedents with dementia (median age 88), 66.4% living at home were hospitalised in the last three months of life, compared to 41.0% in care homes. Contact with general practitioners in-person, district or community nurses, and specialist palliative care were each associated with lower risk of hospitalisation among decedents living at home; corresponding associations were not seen in the care home subgroup. We identified three themes capturing care experiences relevant to hospital use: 1) Service access depends on ability to navigate a fragmented system; 2) Understanding and responding to the needs and preferences of a person with dementia; and 3) Families are an essential, but overlooked, part of the care system. Integrated findings suggest community-based services may reduce hospitalisation through symptom management, continuity of care, care coordination, and supporting end-of-life decision-making and family needs, particularly among decedents living at home.

**Conclusions:** Efforts to improve community-based end-of-life care for people with dementia should prioritise timely access to coordinated, dementia-informed support for individuals and their families, with consideration of how needs and forms of support differ across residential settings.

**Trial Registration:** Not applicable.

## Background

Dementia is an incurable life-limiting illness characterized by progressive decline in cognitive function and accompanying behaviour changes (1). Globally, more than 57 million people are living with dementia, and it is one of the main causes of functional dependency in older people (2). Symptoms interfere with independent functioning and people with dementia increasingly depend on daily support from informal carers and health and care services (3). In the UK, many transition to living full-time in a long-term care facility as symptom severity and dependency increase towards the end of life (4).

People with dementia are at greater risk of hospitalisation than those without, even after accounting for differences in age and physical comorbidities (5–7), and hospitalisations become increasingly frequent towards the end of life (8). People with dementia also experience worse hospital-associated outcomes, including more complications and adverse events during inpatient treatment, significantly longer lengths of stay, increased cognitive decline, and higher mortality rates (9–12). Although hospitalisation may sometimes be clinically appropriate, an admission near the end of life is often not aligned with the preferences of people with dementia or their families (13, 14).

A large proportion of hospital admissions among people with dementia are for concerns that could be treated, or even prevented, via appropriate services in the community setting such as urinary tract infections or pneumonia. (15, 16). In the UK a range of health and care professionals can contribute to community-based care for people with dementia and help support them to remain in their preferred place of care – whether their own home or a care home - until they die (17, 18). General practitioners (GPs) can diagnose and treat many medical conditions in the community, as well as facilitating referrals to other services. Nurses and allied health professionals such as occupational therapists, physiotherapists, speech and language therapists, and dieticians can also identify needs, provide symptom management in the community, assess safety risks and facilitate appropriate environmental modifications (19). Specialist dementia nurses, referred to as ‘Admiral Nurses’ in the UK, are registered nurses with post-registration qualifications or training in dementia care. Social workers address care and support needs, and coordinate access to social care services, including home care, respite placements, and care home placement (20). Specialist palliative care teams aim to improve quality of life for people with life-limiting illness by addressing physical, psychological, social and spiritual needs (21). These community services can continue to play a role in the care of people with dementia living in a care home (22, 23).

Improving end-of-life care and reducing avoidable hospitalisations at the end of life among people with dementia is an urgent public health priority, both globally (3) and in the UK where dementia is the leading cause of death (24). The National Health Service (NHS) 10-year Health Plan for England prioritises shifting care from hospitals into the community (25), and is supported by the upcoming Modern Service Frameworks for palliative and end-of-life care (26), and for frailty and dementia (27). These policy commitments underscore the importance of strengthening community-based care for people with dementia towards the end of life. However, it is not fully understood which community-based care services are involved in the care of people with dementia towards the end of life, nor how their use relates to hospitalisation.

The aim of this study is to investigate the relationship between community-based care services and hospitalisation in the last three months of life among people with dementia in England and Wales. Our research objectives were to:

1. describe the use of primary and community care services among people with dementia in their last three months of life,
2. estimate the association between primary and community care service contact and hospital admission,
3. explore bereaved relatives’ experiences of accessing and using primary and community care services, and
4. integrate our quantitative and qualitative findings to better understand the relationship between primary and community care service use and hospital admission in this population.

## Methods

### Study design

We conducted a mixed-methods secondary analysis of cross-sectional data from a nationally representative mortality follow-back survey. We followed a pragmatic approach (28), and used a convergent-parallel design -first analysing the quantitative and qualitative data separately, then integrating the findings (29).

For the quantitative component, we used the Strengthening the Reporting of Observational Studies in Epidemiology (STROBE) cross-sectional studies criteria (30) as a guide (see Additional File 1). Our reporting of the qualitative analysis was informed by relevant recommendations from the Consolidated Criteria for Reporting Qualitative Research (COREQ) (31). For the mixed-methods study as a whole, we followed the Good Reporting of a Mixed Methods Study (GRAMMS) guidelines (32) to improve the quality and transparency of this manuscript (see Additional File 2).

### Data collection (Better End of Life survey data)

In 2023, as part of the Better End of Life programme (33), mortality data from the Office for National Statistics was used to identify a nationally representative sample of 3,000 adult deaths in England and Wales, excluding sudden deaths. A mortality follow-back survey was sent to the adult family members who had registered their relative’s death 6-10 months earlier. The survey, a modified version of the QUALYCARE survey (34), was designed to collect information about experiences and outcomes of dying, death, and bereavement from the perspective of the bereaved relatives. The survey comprised both closed-ended multiple choice and open-ended free-text responses, across sections that collected, among other information, data on sociodemographic and clinical characteristics of decedents, decedents’ needs and care received during the last three months of life, and the family respondents’ experiences during this time. One validated instrument included in the survey was the Client Service Receipt Inventory, a widely used retrospective measure of health and social care service utilisation (35). Details of participant sampling and the survey items have been previously reported (33, 36).

### Study sample

Surveys regarding decedents for whom dementia was reported to be a comorbidity or cause of death were included in this study.

### Quantitative analysis

#### Exclusion criteria

Surveys were excluded if the decedent had been hospitalised throughout the whole of their last three months of life, or if they were missing hospitalisation data.

#### Variables

Hospitalisation, our outcome variable, was dichotomised (yes, no) based on any overnight hospital admission in the past three months of life.

For each of the eleven primary or community care services we investigated, use was measured as a binary variable (yes, no) based on the decedent having contact with that service in the last three months of life. The services were: a general practitioner (GP) in person, GP by telephone, district or community nurse, specialist dementia nurse, other specialist nurse (e.g. frailty nurse), specialist palliative care team member, occupational therapist (OT), physiotherapist (PT), speech and language therapist (SALT), dietician, psychologist, or social worker.

Residence type was coded as ‘home’, ‘care home’, or ‘other’ based on where the decedent primarily lived during the final three months of life. ‘Home’ included living in their own home or the home of a relative or friend. ‘Care home’ included residence in a long-term care facility, listed on the original survey as either “a nursing home” (i.e. a long-term care facility with nursing staff) or “a residential home” (i.e. long-term care facility without on-site nurses). If a decedent had spent the majority of their last three months in hospital, residence type was coded according to where they were residing before admission to hospital. Residence types other than home or care home were very rare amongst decedents.

Covariates included in the regression modelling were selected a priori as potential confounders based on clinical knowledge and previous literature (5, 6, 22, 37). These included age, gender, financial status (“Living comfortably”, “Doing alright”, “Just about getting by” or “Finding it difficult), living alone (yes, no), number of comorbidities, and concurrent cancer diagnosis.

Full variable definitions, and the survey questions from which they were constructed are available in Additional File 3.

#### Statistical analyses

Characteristics of respondents and decedents were summarised using frequency and percentage for categorical variables, and median and interquartile range for continuous variables. Primary and community care service use was summarised as a proportion of decedents, presented for the overall study sample and stratified by residence type (home, care home).

To estimate the association between use of a primary or community care service and hospitalisation, we fitted separate multivariable regression models for each care service, treating each service in turn as the explanatory variable. We restricted regression modelling to services where at least 20% of the overall sample had ‘exposure’ (i.e., contact with the service) to reduce multiple testing and the risk of overfitting the models. We used Poisson regression with robust error variance, an approach recommended to model the relative risk of binary outcomes when the outcome is common (38).

For each service, we present the risk ratios (RR), 95% confidence intervals (CI), and p-values from three progressively adjusted models: a model minimally adjusted for decedent age at death and gender; Model 1 additionally adjusted for country of residence, financial status, living alone status, number of comorbidities, and concurrent cancer diagnosis; and Model 2 further adjusted for use of the other care services. We fitted these two adjusted models (Model 1 and Model 2) for each service to reflect our uncertainty about whether the services act as confounders or mediators for the association of interest. Both were considered exploratory. In each model we included an interaction term between the care service and residence type to derive the relative risk of hospitalisation specific for decedents from care homes and decedents from home.

Because decedents who spent longer periods in hospital had less time to receive community-based care, we conducted a sensitivity analysis restricted to only decedents who spent less than 30 days in hospital during the last three months of life.

We used complete cases for the regression analyses and report the extent of missing data. All quantitative data analyses were conducted using Stata version 19 (39).

### Qualitative analysis

#### Inclusion criteria

All surveys where the respondent had provided a free-text response to at least one of the eight open-ended survey questions (see Box 1) where included.

##### Box 1. Open-ended survey questions.

1. Please feel free to comment on the support received (or not received) from the palliative care team.
2. Were there any services that you or your relatives found difficult to access or unable to access? Please name services and reason for difficulty.
3. Please feel free to write details about aspects of the care that you were unhappy with here or in the blank sheet at the end of the questionnaire.
4. Please feel free to comment how you feel about the way this [that your relative may die] was discussed (or not discussed).
5. If yes [your relative discussed their preference about where they wanted to die with a health or care professional], please feel free to comment how you feel about the way this was discussed (or not discussed).
6. If yes [their preference about where they wanted to die changed during the last 3 months], in what ways did it change and why do you think that might have been?
7. Please feel free to make any comments about choices and preferences related to where they died and the circumstances surrounding their death.
8. If there is anything else you would like to tell us about any aspect of the care received or care you would have liked to receive, please use the space below.

#### Framework analysis

We conducted an inductive framework analysis, following the five-stage approach described by Ritchie and Spencer: familiarisation, identifying a thematic framework, indexing, charting, and mapping and interpretation (40). The analysis was undertaken by RD, a female junior researcher with a nursing background; TJ, a female post-doctoral palliative care researcher who was also involved in the primary data collection; and TC, a male medical doctor who practices in the NHS.

RD familiarised herself with the data through repeated reading of complete surveys, recording analytic notes throughout. An initial inductive thematic framework was then developed from both a priori concepts informed by the survey questions and notions identified during familiarisation. Using this framework, TC and TJ each indexed 10% of surveys, with subsequent discussions informing framework revision, including theme structure. RD applied the revised framework to index all the surveys, using NVivo 15 (41). Indexed data were charted using the Framework Matrices function in NVivo, arranged with individual respondents as rows and themes and subthemes as columns. Separate charts were created by residence type to facilitate analysis within and comparisons across these subgroups. Although hospitalisation status was considered during interpretation, we used residence type as the main comparator to facilitate integration with the quantitative data. In the final stage, RD used the framework matrices to interpret the data set as a whole and identify key insights, including areas of convergence and divergence between residence type. The final themes were developed by RD and TJ.

Throughout these stages the wider research team acted as ‘critical friends’ bringing different perspectives and expertise to discussions that encouraged critical reflection, challenged emerging interpretations, and informed theme development (42).

### Integration

We used a side-by-side joint display method to integrate quantitative results and qualitative findings together. The joint display facilitated the development of meta-inferences by bringing together conceptually related quantitative associations and qualitative findings to consider how experiences of primary and community care might help explain patterns of service use, hospitalisation, and the associations between them (29, 43). The integration was undertaken by RD, TJ, KS, a professor and practitioner of palliative care, and LEW, a postdoctoral researcher in palliative dementia care.

### Patient and public involvement

Patient and Public Involvement (PPI) representatives from the wider Better End of Life programme helped shape the study aim. For this study, a separate, study-specific PPI group was established, comprising one person living with dementia and four current or former family carers of people with dementia. This group was engaged throughout the study to provide input on the study design and support the interpretation and communication of findings.

### Ethical Approval

Ethical approval for the Better End of Life Survey was obtained from the King’s College London Research Ethics Committee (HR/DP-21/22-24690) and permits use of the data for secondary analysis. Informed consent was obtained from each participant.

## Results

### Survey responses & respondent characteristics

Of 1,194 returned surveys, 360 related to decedents who died with, or from, dementia. After excluding surveys regarding decedents who had been hospitalised throughout the whole of their last three months of life (n=13), and those missing hospitalisation data (n=8), the quantitative dataset included 339 surveys. The qualitative dataset (i.e., all surveys which contained answers to at least one open-ended question) included 310 surveys. There were 293 surveys common to both analyses: 46 were unique to the quantitative dataset and 17 to the qualitative dataset.

Respondents were mostly women (62.5%) with a median age of 64 (interquartile range (IQR) 58 – 71). Most were the child of the decedent (68.8%), 16.9% were the spouse or partner, 3.1% were siblings, and 11.2% were “other” such as niece or a son-in-law.

Respondent characteristics are detailed in Additional file 4.

### Quantitative results

#### Decedent characteristics

Decedent characteristics are detailed in Table 1. Overall, the median age was 88 (IQR 83 – 93), 60.5% of decedents were women, and the majority (95.6%) were identified as White British. The majority (78.8%) were reported as “doing alright” or “living comfortably” financially, whereas 18.6% were described as “just getting by” or “finding it difficult”. Most (81.1%) had more than one comorbid condition in addition to dementia. Of the 339 decedents, 212 (62.5%) had been living in a care home, and 125 (36.9%) at home. Residence type was “other” for two (0.6%) decedents). Comparing characteristics by residence type, decedents who were living in a care home were older, more commonly women, and more likely to have lower reported financial circumstances. Decedents living at home were more likely to have comorbidities, and more likely to have a concurrent cancer diagnosis than those in care homes.

**Table 1.** Sociodemographic characteristics of decedents overall and by residence type.

| **Decedent Characteristic** | **Overall<br>N = 339<br>n (%)** | **Residence Type\*** |  |
|  |  | **Home<br>N = 125<br>n (%)** | **Care Home<br>N = 212<br>n (%)** |
|---|---|---|---|
| Country of residence |  |  |  |
| England | 184 (54.3) | 73 (58.4) | 111 (52.4) |
| Wales | 150 (44.2) | 50 (40.0) | 98 (46.2) |
| Missing | 5 (1.5) | 2 (1.6) | 3 (1.4) |
| Ethnicity |  |  |  |
| White British | 324 (95.6) | 120 (96.0) | 202 (95.3) |
| All other ethnic groups | 15 (4.4) | 5 (4.0) | 10 (4.7) |
| Missing | 0 (0.0) | 0 (0.0) | 0 (0.0) |
| Age (median (IQR)) | 88 (83, 93) | 86 (80, 90) | 90 (84, 93) |
| Missing | 2 (0.6) | 1 (0.8) | 1 (0.5) |
| Decedent gender |  |  |  |
| Female | 205 (60.5) | 61 (48.8) | 143 (67.5) |
| Male | 131 (38.6) | 64 (51.2) | 66 (31.1) |
| Missing | 3 (0.9) | 0 (0.0) | 3 (1.4) |
| Financial circumstances |  |  |  |
| Living comfortably | 139 (41.0) | 55 (44.0) | 83 (39.2) |
| Doing alright | 128 (37.8) | 56 (44.8) | 71 (33.5) |
| Just about getting by or finding it difficult | 63 (18.6) | 13 (10.4) | 50 (23.6) |
| Missing | 9 (2.7) | 1 (0.8) | 8 (3.8) |
| Lived alone |  |  |  |
| No | 303 (89.4) | 90 (72.0) | 212 (100.0) |
| Yes | 34 (10.0) | 34 (27.2) | 0 (0.0) |
| Missing | 2 (0.6) | 1 (0.8) | 0 (0.0) |
| Number of comorbidities |  |  |  |
| None | 64 (18.9) | 15 (12.0) | 49 (23.1) |
| One | 114 (33.6) | 42 (33.6) | 71 (33.5) |
| Two | 80 (23.6) | 36 (28.8) | 44 (20.8) |
| Three or more | 81 (23.9) | 32 (25.6) | 48 (22.6) |
| Missing | 0 (0.0) | 0 (0.0) | 0 (0.0) |
| Concurrent cancer diagnosis |  |  |  |
| No | 282 (83.2) | 97 (77.6) | 183 (86.3) |
| Yes | 57 (16.8) | 28 (22.4) | 29 (13.7) |
| Missing | 0 (0.0) | 0 (0.0) | 0 (0.0) |
| One or more hospital admissions in last 3 months of life |  |  |  |
| No | 168 (49.6) | 42 (33.6) | 125 (59.0) |
| Yes | 171 (50.4) | 83 (66.4) | 87 (41.0) |

**Notes**: Percentages are column percentages. Ethnicity categories were collapsed due to small numbers in minoritised groups.
\*Residence type was “other” for 2 surveys.
IQR – interquartile range.

#### Hospitalisation

Overall, 50.4% of decedents were hospitalised at least once in their last three months of life. A higher proportion of decedents living at home were hospitalised (66.4%) compared to those who were living in a care home (41.0%).

#### Primary and community care service use

Use of primary and community care services is reported in Table 2. The most commonly utilised service overall and across both residence types was in-person contact with a GP (73.7% of all decedents, 65.6% at home, 78.8% in a care home). Contact with a district or community nurse was the second most reported (47.2% overall), with prevalence higher amongst decedents at home (64.0%) compared to those in care homes (36.8%). GP contact by telephone was the third most commonly used service overall (37.5%) and was also higher amongst decedents from home (52.0%) compared to those in care home (28.3%). Less than a third of decedents had contact with a specialist palliative care team (27.7% overall, 25.6% home, 29.2% care home), and roughly one in five had contact with a social worker (20.4% overall, 23.2% home, 18.9% care home). Roughly one in ten decedents had contact with a dementia nurse, both overall (9.7%) and across residence types (8.8% home, 10.4% care home). Nearly one in five decedents from home had contact with an OT (17.6%), but very few decedents from either residence type had contact with other allied health professionals (PT, SALT, dietician) or contact with other nurses.

**Table 2.**
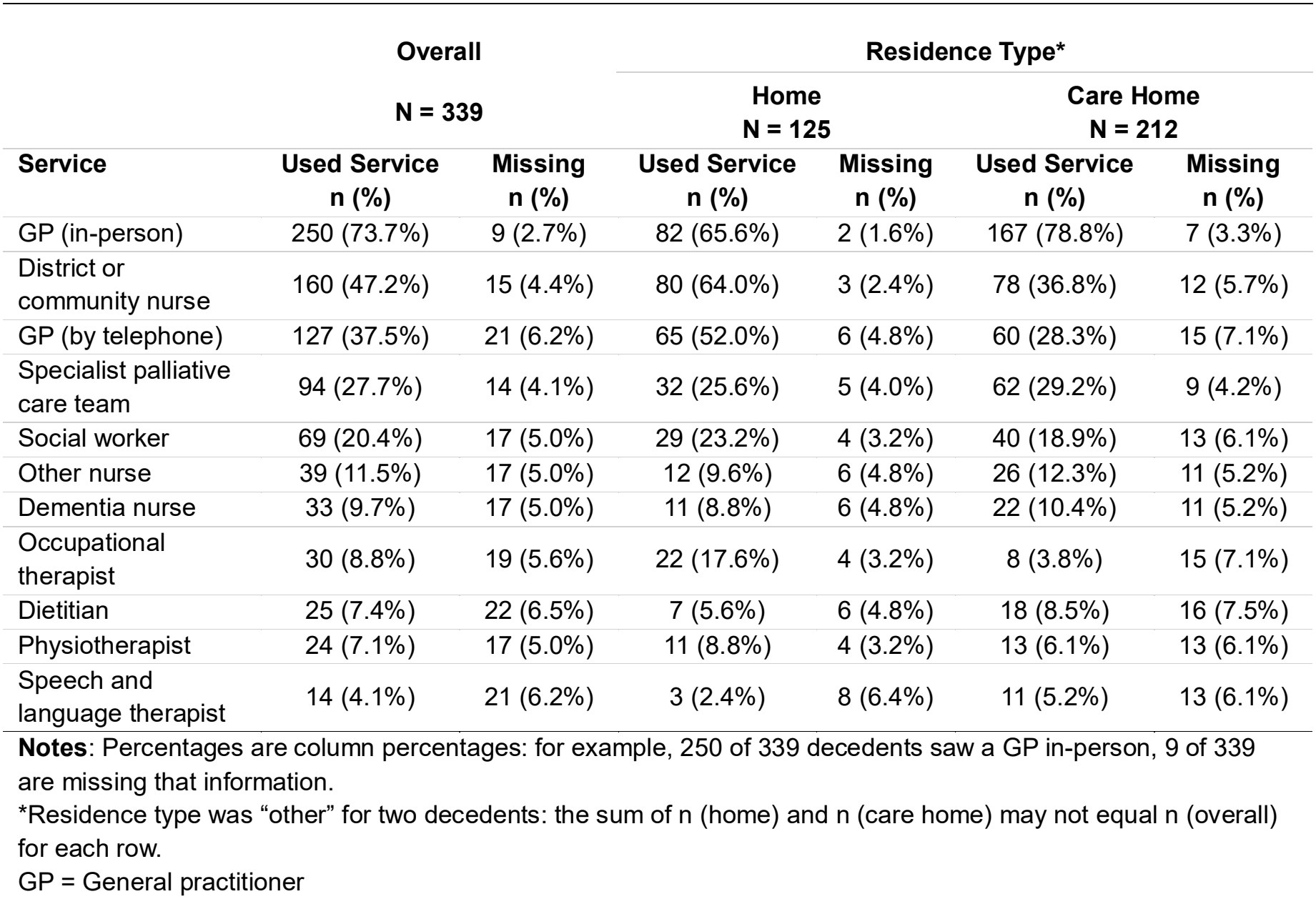
Proportion of decedents who used each primary or community-based care service in the last three months of life, by residence type.

#### Association between the use of primary or community care services and hospitalisation

For decedents living at home, the proportion hospitalised was lower among those who had received certain care services: in-person GP care (53.7% vs 90.2%), district or community nursing (56.3% vs 83.3%), specialist palliative care (50.0% vs 70.5%) and social work services (58.6% vs 67.4%) (see Table 3). A similar pattern was observed for most remaining services. In contrast, the proportion hospitalised was similar among those who had telephone contact with a GP and those who did not (64.6% vs 68.5%). For decedents living in care homes, differences in hospitalisation according to care service contact was less pronounced, and the direction of association varied. For example, hospitalisation was less common among care home residents who had had an in-person GP visit (36.5% vs 55.3%) or contact with a dementia nurse (22.7% vs 43.6%) but was more common among those who had received specialist palliative care (43.5% vs 36.9%).

**Table 3.** Proportion of decedents hospitalised or not, according to use of each primary or community care service, stratified by residence type.

| **Service** | **Home** |  | **Care Home** |  |
|  | **Not hospitalised** | **Hospitalised** | **Not hospitalised** | **Hospitalised** |
|---|---|---|---|---|
| GP (in-person) |  |  |  |  |
| Yes | 38/82 (46.3%) | 44/82 (53.7%) | 106/167 (63.5%) | 61/167 (36.5%) |
| No | 4/41 (9.8%) | 37/41 (90.2%) | 17/38 (44.7%) | 21/38 (55.3%) |
| Missing | 0 | 2 | 2 | 5 |
| District or community nurse |  |  |  |  |
| Yes | 35/80 (43.8%) | 45/80 (56.3%) | 44/78 (56.4%) | 34/78 (43.6%) |
| No | 7/42 (16.7%) | 35/42 (83.3%) | 75/122 (61.5%) | 47/122 (38.5%) |
| Missing | 0 | 3 | 6 | 6 |
| GP (by telephone) |  |  |  |  |
| Yes | 23/65 (35.4%) | 42/65 (64.6%) | 33/60 (55.0%) | 27/60 (45.0%) |
| No | 17/54 (31.5%) | 37/54 (68.5%) | 83/137 (60.6%) | 54/137 (39.4%) |
| Missing | 2 | 4 | 9 | 6 |
| Specialist palliative care team |  |  |  |  |
| Yes | 16/32 (50.0%) | 16/32 (50.0%) | 35/62 (56.5%) | 27/62 (43.5%) |
| No | 26/88 (29.5%) | 62/88 (70.5%) | 89/141 (63.1%) | 52/141 (36.9%) |
| Missing | 0 | 5 | 1 | 8 |
| Social worker |  |  |  |  |
| Yes | 12/29 (41.4%) | 17/29 (58.6%) | 23/40 (57.5%) | 17/40 (42.5%) |
| No | 30/92 (32.6%) | 62/92 (67.4%) | 95/159 (59.7%) | 64/159 (40.3%) |
| Missing | 0 | 4 | 7 | 6 |
| Other nurse |  |  |  |  |
| Yes | 8/12 (66.7%) | 4/12 (33.3%) | 14/26 (53.8%) | 12/26 (46.2%) |
| No | 33/107 (30.8%) | 74/107 (69.2%) | 104/175 (59.4%) | 71/175 (40.6%) |
| Missing | 1 | 5 | 7 | 4 |
| Dementia nurse |  |  |  |  |
| Yes | 5/11 (45.5%) | 6/11 (54.5%) | 17/22 (77.3%) | 5/22 (22.7%) |
| No | 36/98 (33.3%) | 72/98 (66.7%) | 101/179 (56.4%) | 78/179 (43.6%) |
| Missing | 1 | 5 | 7 | 4 |
| Occupational therapist |  |  |  |  |
| Yes | 10/22 (45.5%) | 12/22 (54.5%) | 3/8 (37.5%) | 5/8 (62.5%) |
| No | 31/99 (31.3%) | 68/99 (68.7%) | 114/189 (60.3%) | 75/189 (39.7%) |
| Missing | 1 | 3 | 8 | 7 |
| Dietitian |  |  |  |  |
| Yes | 4/7 (57.1%) | 3/7 (42.9%) | 10/18 (55.6%) | 8/18 (44.4%) |
| No | 37/112 (33.0%) | 75/112 (67.0%) | 108/178 (60.7%) | 70/178 (39.3%) |
| Missing | 1 | 5 | 7 | 9 |
| Physiotherapist |  |  |  |  |
| Yes | 3/11 (27.3%) | 8/11 (72.7%) | 6/13 (46.2%) | 7/13 (53.8%) |
| No | 39/110 (35.5%) | 71/110 (64.5%) | 112/186 (60.2%) | 74/186 (39.8%) |
| Missing | 0 | 4 | 7 | 6 |
| Speech and language therapist |  |  |  |  |
| Yes | 0/3 (0.0%) | 3/3 (100.0%) | 4/11 (36.4%) | 7/11 (63.6%) |
| No | 40/114 (35.1%) | 74/114 (64.9%) | 115/188 (61.2%) | 73/188 (38.8%) |
| Missing | 2 | 6 | 6 | 7 |

**Notes:** Cells are n (row percent) with all data stratified by residence type.
GP = General practitioner

The estimated relative risks for hospitalisation according to services used are reported in Table 4. For decedents living at home, contact with a GP in-person or a district or community nurse were each associated with a lower risk of hospitalisation in the minimally adjusted models (RR 0.60, 95% CI 0.48-0.76; and RR 0.67, 95% CI 0.53-0.85 respectively). These associations remained significant in the Model 1 analyses (0.64, 0.51-0.80 and 0.69, 0.54-0.86 respectively) as well as after adjusting for use of other care services in the Model 2 analyses (0.65, 0.50-0.84 and 0.73, 0.56-0.96 respectively). There was no statistically significant association between specialist palliative care and hospitalisation in the minimally adjusted model (RR 0.70, 95% CI 0.49-1.01); a significant negative association was observed in Model 1 (0.66, 0.46-0.93), but this was attenuated and no longer statistically significant in Model 2, which additionally adjusted for use of other services (0.73, 0.51-1.05). For decedents living in care homes, the minimally adjusted model suggested having contact with a GP in-person was associated with a decreased risk of hospitalisation, but this association was no longer significant once adjusted for additional covariates in Model 1 (0.69, 0.47-1.00) nor in Model 2 which additionally adjusted for use of other services (0.73, 0.49-1.10). We found no evidence of an association between either GP phone contact or social worker contact, and hospitalisation in either the home or care home group.

**Table 4.**
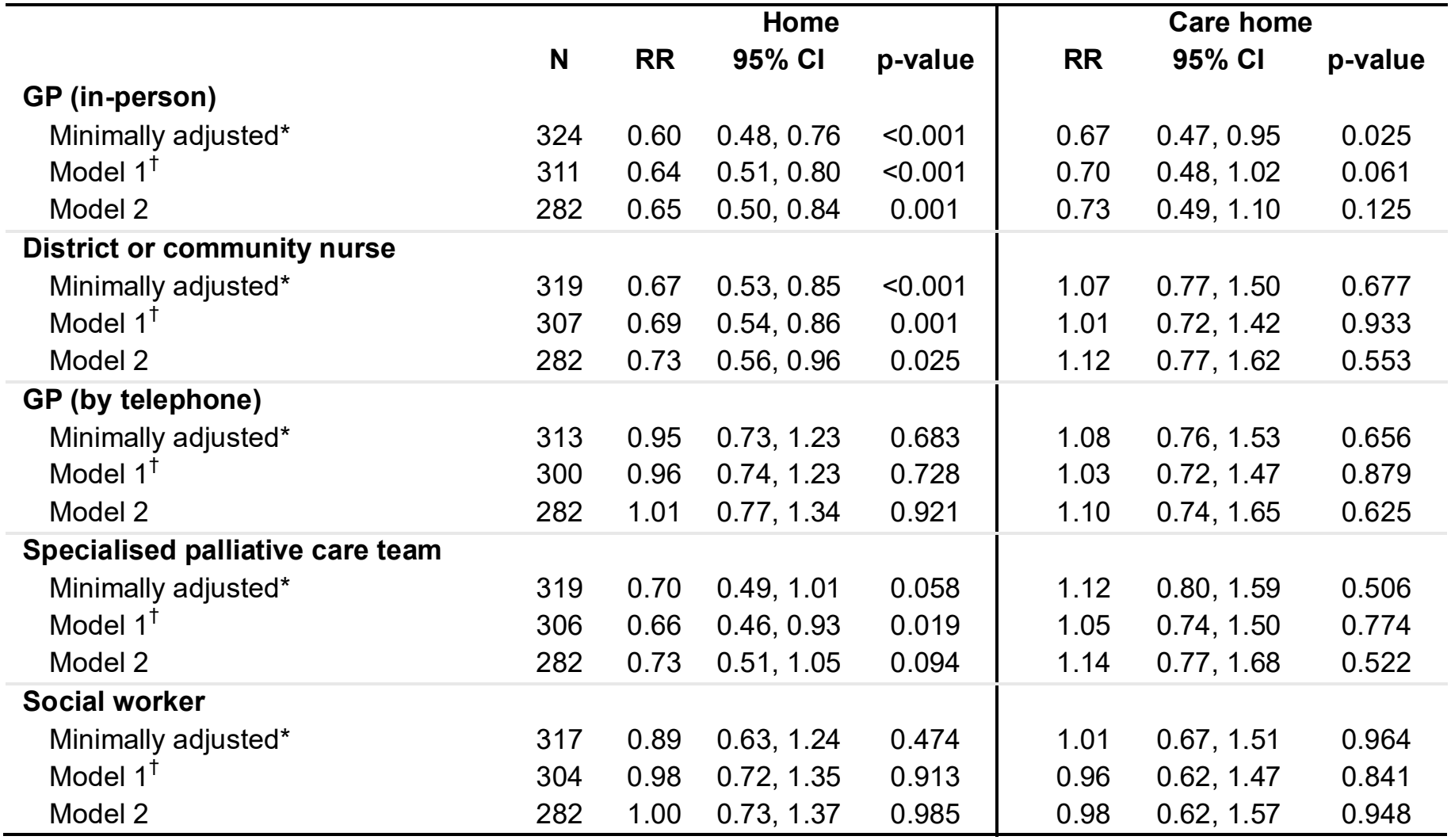
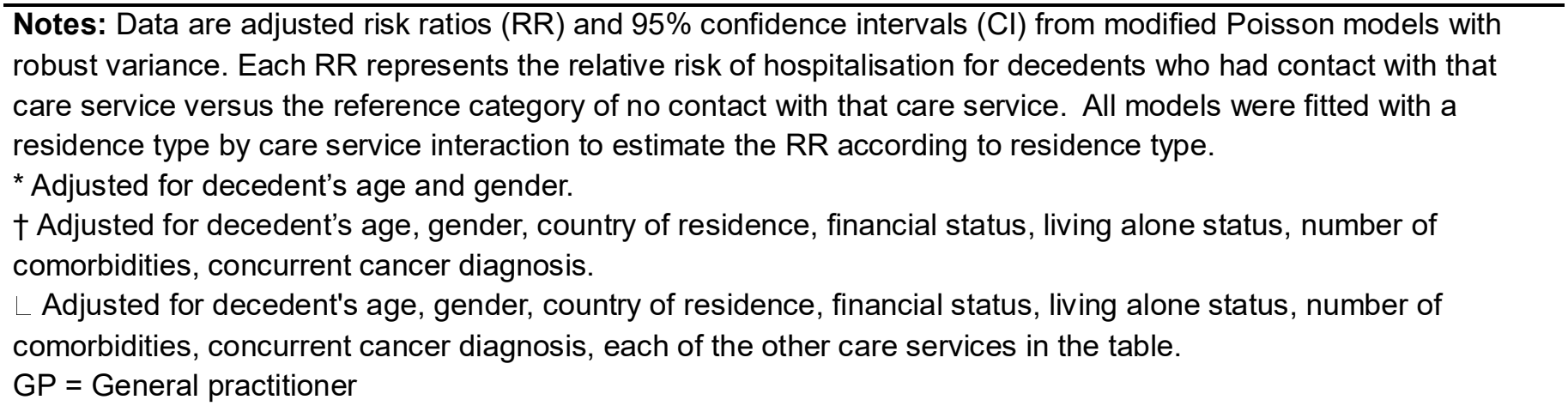
Associations between contact with different primary or community care services and hospitalisation, according to residence type.

|  |  | **Home** |  |  | **Care home** |  |  |
|  | **N** | **RR** | **95% CI** | **p-value** | **RR** | **95% CI** | **p-value** |
|---|---|---|---|---|---|---|---|
| **GP (in-person)** |  |  |  |  |  |  |  |
| Minimally adjusted* | 324 | 0.60 | 0.48, 0.76 | <0.001 | 0.67 | 0.47, 0.95 | 0.025 |
| Model 1<sup>†</sup> | 311 | 0.64 | 0.51, 0.80 | <0.001 | 0.70 | 0.48, 1.02 | 0.061 |
| Model 2 | 282 | 0.65 | 0.50, 0.84 | 0.001 | 0.73 | 0.49, 1.10 | 0.125 |
| **District or community nurse** |  |  |  |  |  |  |  |
| Minimally adjusted* | 319 | 0.67 | 0.53, 0.85 | <0.001 | 1.07 | 0.77, 1.50 | 0.677 |
| Model 1<sup>†</sup> | 307 | 0.69 | 0.54, 0.86 | 0.001 | 1.01 | 0.72, 1.42 | 0.933 |
| Model 2 | 282 | 0.73 | 0.56, 0.96 | 0.025 | 1.12 | 0.77, 1.62 | 0.553 |
| **GP (by telephone)** |  |  |  |  |  |  |  |
| Minimally adjusted* | 313 | 0.95 | 0.73, 1.23 | 0.683 | 1.08 | 0.76, 1.53 | 0.656 |
| Model 1<sup>†</sup> | 300 | 0.96 | 0.74, 1.23 | 0.728 | 1.03 | 0.72, 1.47 | 0.879 |
| Model 2 | 282 | 1.01 | 0.77, 1.34 | 0.921 | 1.10 | 0.74, 1.65 | 0.625 |
| **Specialised palliative care team** |  |  |  |  |  |  |  |
| Minimally adjusted* | 319 | 0.70 | 0.49, 1.01 | 0.058 | 1.12 | 0.80, 1.59 | 0.506 |
| Model 1<sup>†</sup> | 306 | 0.66 | 0.46, 0.93 | 0.019 | 1.05 | 0.74, 1.50 | 0.774 |
| Model 2 | 282 | 0.73 | 0.51, 1.05 | 0.094 | 1.14 | 0.77, 1.68 | 0.522 |
| **Social worker** |  |  |  |  |  |  |  |
| Minimally adjusted* | 317 | 0.89 | 0.63, 1.24 | 0.474 | 1.01 | 0.67, 1.51 | 0.964 |
| Model 1<sup>†</sup> | 304 | 0.98 | 0.72, 1.35 | 0.913 | 0.96 | 0.62, 1.47 | 0.841 |
| Model 2 | 282 | 1.00 | 0.73, 1.37 | 0.985 | 0.98 | 0.62, 1.57 | 0.948 |

**Notes:** Data are adjusted risk ratios (RR) and 95% confidence intervals (CI) from modified Poisson models with robust variance. Each RR represents the relative risk of hospitalisation for decedents who had contact with that care service versus the reference category of no contact with that care service.  All models were fitted with a residence type by care service interaction to estimate the RR according to residence type.
\* Adjusted for decedent’s age and gender.
† Adjusted for decedent’s age, gender, country of residence, financial status, living alone status, number of comorbidities, concurrent cancer diagnosis.
∟ Adjusted for decedent's age, gender, country of residence, financial status, living alone status, number of comorbidities, concurrent cancer diagnosis, each of the other care services in the table.
GP = General practitioner

We report the extent of missingness and describe complete and incomplete cases in Additional file 5. In the sensitivity analysis restricted to only decedents who spent less than 30 days in hospital, we found similar estimates of association for all services (see Additional file 6).

### Qualitative Results

Of the 310 surveys in the qualitative analysis, 122 regarded decedents who had been living at home, and 186 in a care home (residence type was unknown for two decedents). In total,1096 free-text answers were provided across the eight questions (Box 1). The analysis identified three themes, relating to respondents’ experiences of their and their relative’s contact with care services in the final three months of their relative’s life. Theme 1 reflects the challenges that family members faced as they worked to navigate the health and care system to access services. Theme 2 highlights that when services were used, dementia-informed care, relational continuity, and shared decision-making supported appropriate needs assessment and treatment options, including the decision to escalate to hospital care. Theme 3 captures how many family respondents felt their own needs – as the informal care coordinator and provider – were overlooked and unsupported by the system, and that for some hospitalisation was a result of the family no longer being able to cope.

#### Theme 1: Service access depends on ability to navigate a fragmented system

When asked about difficulty or inability to access care services, respondents most frequently reported challenges with GP services, often related to arranging appointments with, or getting information from, the GP. Some had expected their GP to be more proactive in coordinating and managing the decedent’s care, and expressed disappointment when this did not happen. One participant shared that *“there was no dementia care or advice provided by the GP since diagnosis… The only interaction we had with the GP was repeat prescriptions”* (C912, England, Care home, Not hospitalised). Others identified difficulties accessing social care, home care, dementia-specific support, and palliative care. For some, all services were difficult to access.

> *Accessing all NHS services during the last two months of mum’s life was very challenging. We couldn’t get the services needed at the time needed and the quality of her life was impacted. Although I had power of attorney for health and welfare for Mum it was difficult to coordinate care. While working full-time I had coordinated all health appointments, care provision and emergencies. Communication between the relevant organisations was poor or non-existent.* (A936, England, Home, Hospitalised)

As the quote above illustrates, there was a substantial responsibility borne by families to navigate the health and care system to access care services for the decedent. This sentiment was shared across groups but more prominent amongst respondents whose relative had been living at home at the end of life. Respondents described being the ones who recognised the decedent’s care needs, identified and contacted services, advocated for referrals, and facilitated communication between different care providers or services.

Respondents’ experiences demonstrated multiple layers of difficulties in navigating the health and care system. They gave examples of information barriers, with some noting they were simply not aware of some services or how to access them: *“[We were unable to access] a dementia nurse - we didn’t know, nor were advised, how to go about this”* (A657, England, Home, Hospitalised).

Others described long wait times and delays to care, while some had referrals or requests for services that simply went unanswered: *“I requested a referral [for Alzheimer’s specialist service] on three occasions, explaining that I was having increasing difficulty managing my mother’s mood states, and was concerned about her deterioration. I did not receive a response”* (E788, England, Home, Hospitalised). And while respondents often described their experiences with palliative care services positively, these services were typically reported as becoming a part of care only during the final days, or sometimes hours, of life.

Additionally, some respondents felt that formal assessments underestimated the decedent’s care needs, limiting access to sufficient care and leaving needs unmet as the decedents’ declining health outpaced service responsiveness.

> *The team providing assessment for Continuing Healthcare Funding were unwilling to react to the deterioration in my father’s condition. When he was unable to walk, was incontinent, had vascular dementia, unable to wash or dress himself they said he wasn’t poorly enough to qualify. When they finally agreed to reassess him he passed away within 2-3 days, and no funding was ever received.* (C535, England, Home, Hospitalised)

In contrast, for some relatives of decedents who were living in a care home, care home staff took responsibility for accessing care services. For example, one participant shared: *“I felt as though communication was not good between healthcare teams. It felt as though care home staff had to chase up professionals often. They did a great job with this”* (A887, England, Care Home, Hospitalised). Care home staff were well positioned to monitor changing care needs and navigate the healthcare system, taking on some of the responsibility that might otherwise fall to families and easing the burden of coordinating care.

Some respondents described how the care home staff’s role in coordinating care improved access to services and enabled needs to be addressed more promptly: *“[after his hospital admission] he went to a care home for the last two months of his life and his care was wonderful. What made a big difference was very easy access to GPs and pain relief”* (H824, Wales, Care home, Hospitalised). Experiences were varied, however, as some respondents described difficulties accessing services in care homes as well: *“It was extremely difficult to access a GP to support the staff in the care home to make difficult end of life decisions”* (E609, England, Care home, Hospitalised).

#### Theme 2: Understanding and responding to the needs and preferences of a person with dementia

Across both home and care home settings, several respondents emphasised the importance of care professionals having adequate knowledge and experience to understand how dementia shapes individual needs and behaviours, and thereby make appropriate decisions about care and treatment, including escalation to acute services. Some respondents attributed poor care experiences to a lack of knowledge about dementia and called for more education and awareness among care providers. Several described situations where care professionals did not sufficiently account for how dementia can alter the presentation of an illness or influence the appropriateness of treatment options. For example, one respondent shared *“My father had faecal impaction, which no-one took seriously. It was the main cause of his agitation and discomfort”* (H794, Wales, Home, Not hospitalised).

Respondents’ experiences also highlighted how relational continuity could enable professionals to better understand the person and their dementia, and thus their needs. When care professionals knew the decedent well, they were better able to interpret behaviours, recognise deterioration, and make appropriate care decisions. For some, a lack of continuity of care professionals led to distress. Familiarity with care professionals appeared particularly important towards the end of life, when the person with dementia’s ability to communicate and express their needs can become increasingly limited.

> *Originally the local council arranged for 2-3 [home care] visits a day, but the pressure on those carers timewise and the turnover of different people meant the experience was very upsetting for my mum. … [after her hospitalisation] we were able to pay for [24-hour home care] for over three years. This meant mum had carers who she knew and could develop a relationship with. ... it made a huge difference to my mum’s well-being for her final years.* (E576, England, Home, Hospitalised)

This sentiment was particularly evident in care home settings, where several respondents’ experiences highlighted that they felt regular staff were more understanding of, and responsive to, residents’ personalities and needs, compared to temporary or agency staff. *“[My husband] had a key carer who looked after him, so she knew when he was unwell and did everything needed for his wellbeing”* (H903, Wales, Care Home, Hospitalised).

Open communication between care providers and families regarding prognosis, goals of care, and treatment options appeared to facilitate shared decision-making about hospitalisation towards the end of life, with consideration to the decedent’s preferences. For example, one respondent described how they received *“excellent care from the GP who discussed the benefits of blood tests and admission. We all agreed it was fruitless to do them”* (F953, Wales, Care home, Not hospitalised).

Respondents often portrayed themselves as the person uniquely positioned to represent their relative’s needs and preferences, and take decisions on their behalf. At times there were disagreements between families and care providers about the appropriateness of hospital care. Some respondents described trying to escalate care while care providers considered it unnecessary:

> *In the last month, we visited to find he was having terrible breathing problems. A palliative care nurse from the home said there was nothing more to be done and that he should not go to the hospital. We disagreed. We felt he should go to the hospital and so he went to A&E.* (C549, England, Care home, Hospitalised)

Conversely, others described care providers who pushed to transfer the decedent to hospital despite the family’s efforts to uphold the decedent’s preference to remain at home:

> *“Community nurses wanted Mum to go into hospital constantly but my mum’s wish was to be at home to be treated. I had to fight to keep Mum out of hospital - this should not be the case”* (A988, England, Home, Hospitalised).

#### Theme 3: Families are an essential, but overlooked, part of the care system

When care services were insufficient or simply absent, families often stepped in to fill the gaps themselves, transitioning from care coordinator and advocate to care provider. When decedents lived at home, family members often managed basic care needs like meals, medication, and personal care, and supported daily life as the decedent’s dependence increased. In some cases, respondents left their jobs to manage caregiving or personally funded additional home care support.

> *My brother sacrificed four years of his life and eventually lost his income because he had experience in psychiatric nursing and was worried about the lack of expertise in dementia evident in most nursing homes*. (C548, England, Home, Not hospitalised)

When respondents reflected on their experiences of end-of-life care, they often situated these experiences within a longer trajectory of caregiving, describing increasing dementia-related care needs and dependency increasing over years, rather than months. Support for families throughout this period was seen as integral – but often overlooked. Many respondents described receiving little guidance, practical or emotional support, or care for themselves, and some highlighted the detrimental physical and emotional toll on the family members: *“[With my Mum’s dementia] we felt very alone at all times with nowhere to turn to. My father’s health deteriorated as a result”* (C824, England, Home, Hospitalised).

Some respondents noted that taking on caregiving themselves created another barrier to accessing the services rather than triggering additional support from the health and care system: *“It seems that the more you are prepared to do for your own family, the less support you receive from the state”* (C548, England, Home, Not hospitalised). This sentiment was more prominent when the decedent had been living at home.

While hospitalisation in the final months of life was often related to acute events, such as injuries from falls or infections, for some decedents from the home setting, hospitalisation was prompted by an acute change in family caregivers’ health. For others, the decedent’s care needs gradually exceeded what the family could provide. *“Because I could not cope at home and agreed to go into hospital for the short time left. Kept him at home for as long as I could”* (F839, Wales, Home, Hospitalised).

However, reaching the limits of family caregiving capacity did not always result in hospitalisation. For some families, previously established relationships with community-based care providers helped facilitate timely access to alternative end-of-life care settings when family caregivers could no longer fully manage the decedent’s needs. For example, one respondent described: *“We couldn’t cope with the pain management anymore, so the dementia nurse got her a bed in a hospice”* (A719, England, Home, Not hospitalised).

From the respondents’ experiences, the level of support available for family members was notably different when their relative was living in a care home, particularly around the end of life.

> *After my mum passed, the care home staff helped me to come to terms with her going and allowed me to share my memories with them. They also checked in every couple of days to see how I was- which was lovely. I am still in touch with them as they were a massive part of mine and mum’s dementia journey*. (H647, Wales, Care home, Not hospitalised)

Respondents’ accounts illustrate how care home staff could provide holistic end-of-life care that extended beyond the needs of the decedent, to consider the practical and emotional needs of the family as well, including bereavement support.

### Integration

Integration of quantitative and qualitative findings provided further insight into how primary and community care service use relates to hospitalisation among people with dementia towards the end of life. Five meta-inferences were developed, and are described in Table 5.

**Table 5.** Integration of quantitative and qualitative results.

| **Quantitative Findings** | **Qualitative Findings** | **Meta-Inferences** |
|---|---|---|
| Hospitalisation was less prevalent among decedents living in care homes, compared to decedents living at home.<br>Among care home residents, there was no evidence of an association between any care service use and hospitalisation. | In care homes, staff often had dementia awareness and provided relational continuity of care. They also held the responsibility for coordinating other services, and provided support to families, especially towards end of life.<br>At home, families often felt alone and unsupported. They utilised hospital care when they could no longer cope with the decedent at home and lacked alternative support services. | The lower prevalence of hospitalisation among care home residents may reflect care home staff’s ability to provide dementia-informed care, continuity of care, and navigate the care system. This is in turn may limit the extent to which hospitalisation is reliant on family caregiving capacity, and mitigating the impact of other community-based care services. |
| Across residence types, in-person GP care was the most frequently used community-based care service.<br>Among decedents living at home, in-person GP contact was associated with lower hospitalisation, but no association between telephone GP services and hospitalisation was found. | GPs were described as key providers of care and information. They facilitated access to other services, and helped families make decisions about treatment and hospitalisation.<br>However, GPs were also the most frequently identified service when respondents described difficulties accessing care. | The association between in-person GP contact and lower hospitalisation may reflect the broader role of GPs in supporting care outside of hospital, beyond clinical management. The absence of a similar association for telephone contact suggests that the benefits of GP involvement may differ according to the mode of contact. Despite the widespread use of GP services, the frequently reported difficulties accessing GP care suggest that high levels of service use may coexist with unmet needs. |
| Among decedents living at home, district/community nursing contact was associated with lower hospitalisation.<br>Contact with specialist dementia nurses was uncommon but appeared crudely associated with lower hospitalisation across both residence settings. | Respondents described positive experiences with district/community and specialist dementia nurses, particularly in relation to end-of-life care provision. Their role in facilitating referrals and access to alternative care settings, including hospices, when needs could no longer be managed at home, was also valued. | Community-based nursing may contribute to lower hospitalisation at the end of life by supporting the monitoring of needs, managing of symptoms, and providing end-of-life care in the community, and facilitating timely transitions to alternative end-of-life care settings. |
| Only 25.6% of decedents living at home and 29.2% of care home residents received specialist palliative care (SPC). Among those living at home, SPC contact was associated with lower hospitalisation when not adjusted for other services. | Across residence types, when specialist palliative care was received, respondents had very positive commentary about the quality of care, although it tended to arrive quite late during a process that respondents characterised in terms of ‘years’ rather than months. | Access to SPC in the community may help prevent hospitalisation at end-of-life through appropriate symptom management, and family support. Earlier involvement of SPC services may be appropriate for people with dementia. |
| Across residence types, contact with physiotherapists, occupational therapists, speech and language therapists, and dieticians was uncommon. | Families described difficulties identifying available support, obtaining referrals, and accessing care. Limited awareness of available services was an added barrier. | Low use of allied health services may reflect barriers to awareness, referral, and access, rather than low need. |

## Discussion

In this mixed-methods study we found that, among people with dementia living at home, contact with a GP (in-person), a district or community nurse, or a specialist palliative care team was associated with a lower likelihood of hospitalisation towards the end of life. We identified three qualitative themes, capturing: 1) how access to community-based services depends on the ability to navigate a fragmented system; 2) the importance of dementia-specific knowledge, relational continuity, and shared-decision making in shaping treatment decisions, including those about hospitalisation; and 3) the overlooked support needs of family members who assumed substantial responsibilities for coordinating and providing care in the community. Integration of these findings informed meta-inferences about the relationship between community-based care services and hospitalisations for people with dementia towards the end-of-life. These meta-inferences are discussed below.

In our study, a lower proportion of care home residents were hospitalised in the last three months of life compared with lose living at home, and no statistically significant associations were observed between contact with individual primary or community care services and hospitalisation for care home residents. Previous research suggests that care home residency, particularly facilities with on-site nursing, may reduce the need for hospital care, with longer care home stays associated with fewer hospital admissions and attendances (44, 45). Our qualitative findings highlight the role of care home staff in providing routine care, and monitoring for changing needs. Staff familiarity with residents was particularly important for recognising deterioration among people with dementia, which is consistent with previous research that has shown relational continuity of care can facilitate earlier identification and management of care needs (46). The lower prevalence of hospitalisation among care home residents may also partly reflect care home staff’s ability to provide dementia-informed care outside of hospital, and coordinate access to other community-based care services. This may limit the extent to which hospitalisation is reliant on family caregiving capacity, and may explain why contact with individual care services, such as GPs, may have less impact on hospitalisation in this setting. This meta-inference aligns with the Enhanced Health in Care Homes programme in the UK, which promotes proactive and coordinated approaches to care through closer integration between care homes, primary care, community services, specialist services and local authorities (47) and has been found to be associated with decreased emergency admissions (48).

The association we found between in-person GP contact and lower hospitalisation among decedents living at home may reflect the wider role GPs play beyond the assessment and treatment of clinical symptoms. In our study, GPs were described as having an important role in providing information about prognosis and treatment options, facilitating access to other community-based services, and supporting end-of-life decision-making, including decisions about hospitalisation. This aligns with findings from a systematic review on the role of GPs in palliative care (49), which highlighted how patients and carers valued when GPs coordinated health care and health information. This support may help family carers of people with dementia navigate uncertainty and make informed decisions around treatment and hospitalisation. The absence of a similar association for telephone-contact with GPs may suggest that, in the context of dementia, the benefit of remote consultations is more limited. Despite GP services being the most utilised service in our study, the frequently reported difficulties accessing GP care suggest that high levels of service use coexist with unmet needs. In Green et al.’s review, the most important aspect for patients nearing the end of life was accessibility of the GP (49).

Similarly, community-based nursing may contribute to lower hospitalisation at the end of life by monitoring needs, managing symptoms, and providing end-of-life care at home, or facilitating timely transitions to alternative end-of-life care settings. This meta-inference aligns with evidence that district nurses play an important role in coordinating care and supporting people with dementia to remain at home through periods of deteriorating health and increasing dependency – despite reported gaps in their dementia-specific knowledge and skills and a need for more specialist support (50). In our study, only one in ten people with dementia had contact with a specialist dementia nurse, consistent with recent findings from Dementia UK that highlight limited access to specialist dementia nursing at the end of life (51). The role of community nurses in reducing avoidable hospitalisations may be even stronger if organisations responsible for the planning and delivery of community nursing services prioritised relational-continuity, dementia-specific training, and improved access to specialist dementia nurses.

Our study supports calls for earlier routine involvement of specialist palliative care in the care of people with dementia in the community (52, 53). Our findings suggest that access to specialist palliative care in the community may help prevent hospitalisation at end of life through symptom management, and by supporting family carers’ capacity to continue providing care at home. However, this finding should be interpreted cautiously as the quantitative result was no longer statistically significant after adjusting for contact with the other community-based services. Consistent with previous research (54), specialist palliative care was relatively uncommon in our study. And although respondents often described their experiences with palliative care services positively, these services were typically reported as part of care only in the final days of life. Respondents did not identify this as a delay in care or shortcoming, which may reflect a broader public perception about palliative care as specific to end-of-life care rather than a service which can support people throughout all stages of a life-limiting illness (55). Our study suggests that opportunities for, and benefits of, earlier involvement of palliative care services may have been missed. Characteristics of the final stage of life in dementia are not clearly defined and recognising when a person with dementia is approaching the end of life remains challenging (45, 56). Earlier identification of palliative needs and referral to specialist services based on need rather than prognosis, may help reduce avoidable hospital admissions (57–59), and better support patients with dementia and their families towards the end of life.

A key finding from our qualitative analysis is the central, yet often unsupported, role of family carers, and exposes how fragile the care situation is when families are left alone compensating for gaps in formal services. Respondents frequently described assuming responsibility for identifying needs, contacting and coordinating services, and making decisions about care, including about when to utilise hospital services, all while managing a high level of uncertainty. This is consistent with evidence that caring for a person with dementia is associated with substantial caregiver burden that increases with the complexity and severity of unmanaged symptoms (60) and intensifies towards the end of life (61, 62). The cumulative physical or emotional toll on family carers can lead to crises that trigger emergency service use and hospital admission (63, 64), especially when facing challenges to access health and social care services (65). Our findings suggest that primary and community care services may reduce hospitalisation among people living at home partly by supporting family carers’ capacity to cope with increasing care needs. In contrast, a lack of family-focused support may contribute to the risk of hospitalisation.

The substantial reliance on family carers to facilitate access to, or directly provide, care in the community raises important concerns about the experiences of people with dementia who live with limited or no informal support. Recent estimates suggest that of people with dementia in England who live at home, upwards of 40% may be living alone (66). Given the challenges that family members described in navigating and accessing services on behalf of their relatives, these challenges may be particularly difficult for people with dementia living on their own to manage. Without someone to advocate on their behalf, or fill in the gaps of formal care services, needs that could be addressed within the community may be more likely to be unrecognised and unmet until they escalate to a hospital admission. Designated care navigators may help overcome some of these challenges, although they are currently not consistently available in England (67).

### Strengths and limitations

This study draws on data from a large nationally-representative mortality follow-back survey, enabling exploration of a broad range of primary and community care services while incorporating the first-hand experiences of bereaved family members. Bereaved relatives are well positioned to report on end-of-life care, given their substantial involvement in providing and coordinating care (34). The operationalisation of hospitalisation was informed by people with lived experience, enhancing its relevance. Integrating quantitative and qualitative findings provided a more nuanced understanding of the relationship between service use and hospitalisation; free-text data offered insights into the context, circumstances, and temporality of care decisions and events that could not be established from the quantitative data alone.

Several limitations should be considered. Retrospective proxy-reporting introduces potential recall and reporting bias. Identification of dementia in this study relied on proxy-report, potentially excluding eligible decedents, and information on dementia severity was not available. Service use was defined as a binary, without considering frequency or quality, and may additionally be misclassified when relatives were unaware of contacts, or uncertain of their professional classification. Changes in residence (e.g. a transition from home to care home) during the last three months of life may have resulted in misclassification of service use relative to residence type. We combined nursing homes and residential care homes for the statistical analysis, which may have obscured associations if these differed between the two groups. Finally, primary and community care use and hospitalisation were assessed over the same three-month period, limiting us from establishing a temporal association – although free-text data provided contextual insight. The higher prevalence of hospitalisation among these service users may also reflect referrals to these services that were initiated during or following hospitalisation, rather than service contact preceding hospitalisation. We also did not have data on reason for hospitalisation outside of incidental free-text mention.

The nature of mortality follow-back surveys likely underrepresents the experiences of people without close family, and privileges perspectives of the role of family carers. Moreover, our study may not adequately capture the experiences of people living with socioeconomic disadvantage – the majority of decedents were reported to be financially ‘doing alright’ or ‘living comfortably’. Given the known impact of socioeconomic deprivation on experiences of dementia, further research exploring experiences of accessing and receiving community-based care towards the end of life among these populations is warranted.

## Conclusion

Hospitalisation among people with dementia approaching the end of life is common. Community-based services, particularly in-person GP contact, district and community nursing, and specialist palliative care, appear to play an important role in reducing potentially avoidable hospitalisations among people with dementia living at home, where families often assume responsibility for identifying needs and coordinating care for extended periods of the illness trajectory. Efforts to improve community-based end-of-life care for people with dementia should prioritise timely access to coordinated, dementia-informed care, considering that needs for care and forms of support are different across residential settings. Importantly, such efforts require not only good support for family carers, but also the development of models of community-based care that do not presume their availability.

## Data Availability

For information about data and materials from the Better End-of-Life survey please contact Professor Katherine Sleeman, Cicely Saunders Institute of Palliative Care, Rehabilitation & Policy, King's College London.

## List of Abbreviations

CI: confidence interval
GP: General practitioner
NHS: National Health Service
OT: Occupational therapy/therapist
PPI: Patient and Public Involvement
PT: Physiotherapy/therapist
RR: relative risk, risk ratio (the ratio of the risks for an event in the exposure group to the risks for the non-exposure group).
SPC: Specialist palliative Care

## Declarations

### Ethics approval and consent to participate

Ethical approval for the study from where the data used in this study originates was received from King’s College London Research Ethics Committee (HR/DP-21/22-24690) and permits use of survey data for secondary analysis. All survey respondents provided informed consent. The research was conducted in accordance with the principles of the Declaration of Helsinki. All methods and data management were carried out in accordance with King’s College London Research Ethics guidelines.

### Consent for publication

Not applicable.

### Availability of data and materials

For information about data and materials from the Better End-of-Life survey please contact Professor Katherine Sleeman, King’s College London.

## Authors’ contributions

RD, TJ, KES, LEW, JMD, AEB, FEMM contributed to the design and conception of this study.

TJ, KES, LEW, JMD, AEB, TC, FEMM applied for and secured funding. TJ and KES acquired and curated the Better End of Life Survey data.

RD performed the quantitative and qualitative analyses and the data integration with input from all other authors and drafted the manuscript.

TJ, KES, LEW, TC, AB, JMD, AEB and FEMM contributed to analysis and interpretation of the data and critically reviewed the manuscript.

All authors read and approved the final manuscript.

## Acknowledgements

None

## Additional Files

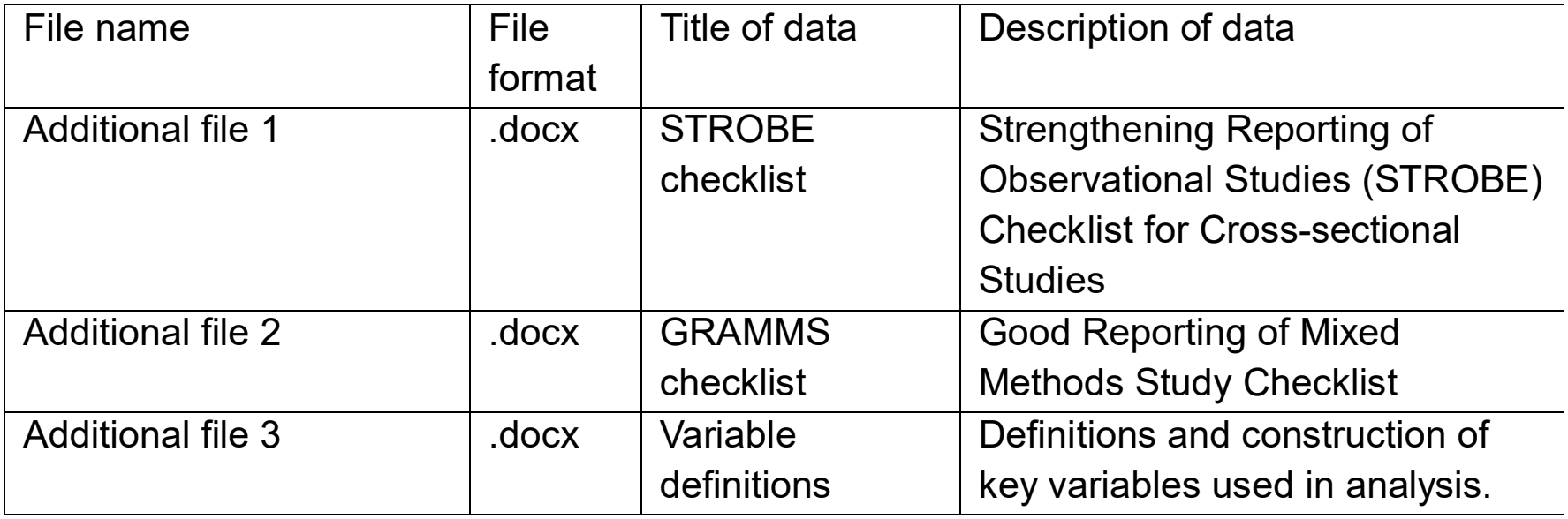
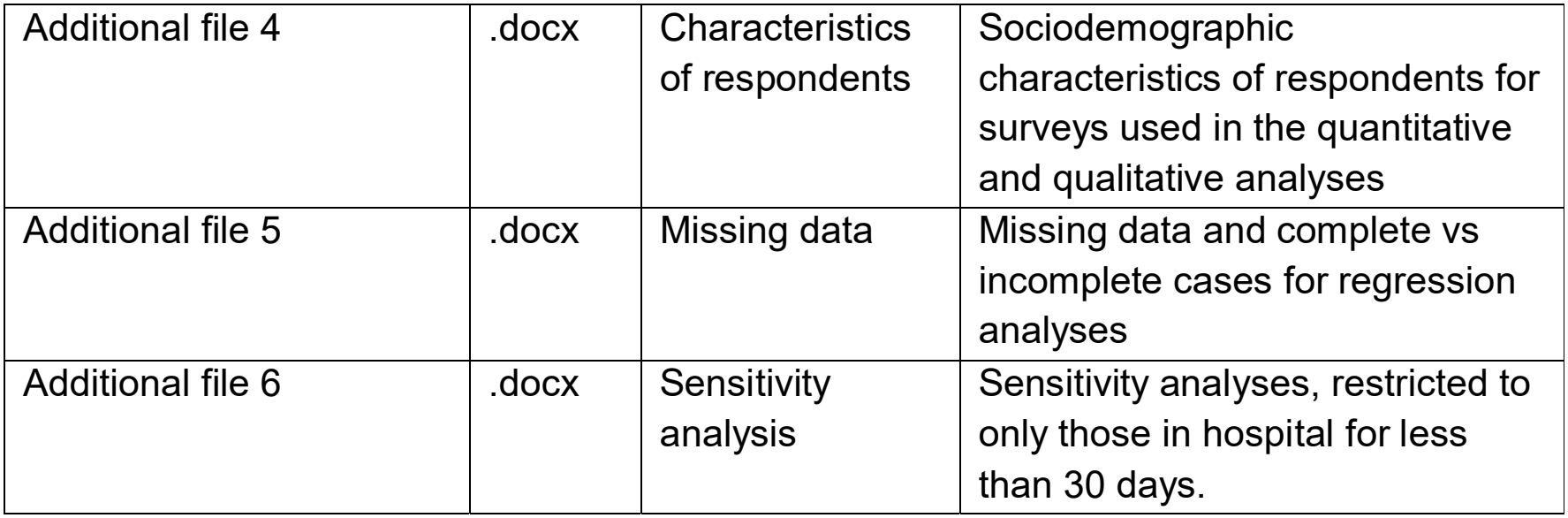

