## Additional file 1 for "Primary and community care service use and hospitalisation among people with dementia in England and Wales in the last three months of life: a mixed-methods secondary analysis"

**Additional File 1.** Strengthening Reporting of Observational Studies (STROBE) Checklist for Cross-sectional Studies

|  | **Item No** | **Recommendation** | **Regarding the Quantitative component of this study** |
| --- | --- | --- | --- |
| **Title and abstract** | 1 | (*a*) Indicate the study’s design with a commonly used term in the title or the abstract | “secondary analysis” |
|  |  |  | “mixed-methods” |
|  |  | (*b*) Provide in the abstract an informative and balanced summary of what was done and what was found | Abstract p 2-3 |
| **Introduction** | | |  |
| Background/rationale | 2 | Explain the scientific background and rationale for the investigation being reported | Background pp 3-4 |
| Objectives | 3 | State specific objectives, including any prespecified hypotheses | Background p 5 |
| **Methods** | | |  |
| Study design | 4 | Present key elements of study design early in the paper | Methods sections “study design” p5; “quantitative analysis” 6-7; and “qualitative analysis”p8-10 “integration” p 10 |
| Setting | 5 | Describe the setting, locations, and relevant dates, including periods of recruitment, exposure, follow-up, and data collection | Methods section “Data collection” p5-6 |
| Participants | 6 | (*a*) Give the eligibility criteria, and the sources and methods of selection of participants | Methods section “Data collection” p5-6 |
| Variables | 7 | Clearly define all outcomes, exposures, predictors, potential confounders, and effect modifiers. Give diagnostic criteria, if applicable | introduced in methods, section “Variables”. p 6-7Detailed in additional file 3. |
| Data sources/ measurement | 8* | For each variable of interest, give sources of data and details of methods of assessment (measurement). Describe comparability of assessment methods if there is more than one group | Methods section “Data collection” p5-6 |
| Bias | 9 | Describe any efforts to address potential sources of bias | Discussion section “strengths and limitations” – biases discussed. p23 |
| Study size | 10 | Explain how the study size was arrived at | n/a (secondary analysis) |
| Quantitative variables | 11 | Explain how quantitative variables were handled in the analyses. If applicable, describe which groupings were chosen and why | introduced in methods, section “Variables”. p 6-7 Detailed in additional file 3 |
| Statistical methods | 12 | (*a*) Describe all statistical methods, including those used to control for confounding | Methods section “statistical Analyses” p7-8 |
|  |  | (*b*) Describe any methods used to examine subgroups and interactions | Methods section “Statistical Analyses” p7-8 |
|  |  | (*c*) Explain how missing data were addressed | Methods section “Statistical Analyses” p7-8 |
|  |  | (*d*) If applicable, describe analytical methods taking account of sampling strategy | n/a |
|  |  | (*e*) Describe any sensitivity analyses | Methods section “Statistical Analyses” p7-8 |
| **Results** | | |  |
| Participants | 13* | (a) Report numbers of individuals at each stage of study—eg numbers potentially eligible, examined for eligibility, confirmed eligible, included in the study, completing follow-up, and analysed | Results section “Survey responses” p11 |
|  |  | (b) Give reasons for non-participation at each stage | n/a (secondary analysis) |
|  |  | (c) Consider use of a flow diagram | Considered, not useful. |
| Descriptive data | 14* | (a) Give characteristics of study participants (eg demographic, clinical, social) and information on exposures and potential confounders | Tables 1 p12-13 and Additional File 4 |
|  |  | (b) Indicate number of participants with missing data for each variable of interest | Tables 1 p12-13 and Additional Files 4 and 5 |
| Outcome data | 15* | Report numbers of outcome events or summary measures | Tables 1 and 3 p12-15 |
| Main results | 16 | (*a*) Give unadjusted estimates and, if applicable, confounder-adjusted estimates and their precision (eg, 95% confidence interval). Make clear which confounders were adjusted for and why they were included | Table 4 p16 |
|  |  | (*b*) Report category boundaries when continuous variables were categorized | n/a |
|  |  | (*c*) If relevant, consider translating estimates of relative risk into absolute risk for a meaningful time period | considered, not useful. |
| Other analyses | 17 | Report other analyses done—eg analyses of subgroups and interactions, and sensitivity analyses | Additional File 6 |
| **Discussion** | | |  |
| Key results | 18 | Summarise key results with reference to study objectives | Discussion p24-28, don’t in context of integrated mixed-methods results and interpretation |
| Limitations | 19 | Discuss limitations of the study, taking into account sources of potential bias or imprecision. Discuss both direction and magnitude of any potential bias | Strengths and limitations p28-29 |
| Interpretation | 20 | Give a cautious overall interpretation of results considering objectives, limitations, multiplicity of analyses, results from similar studies, and other relevant evidence | Discussion p24-28, don’t in context of integrated mixed-methods results and interpretation |
| Generalisability | 21 | Discuss the generalisability (external validity) of the study results | Not relevant to the quantitative results, considering the interpretations are considered at integrated mixed-methods level. |
| **Other information** | | |  |
| Funding | 22 | Give the source of funding and the role of the funders for the present study and, if applicable, for the original study on which the present article is based | In Declarations, p31 |
