## Additional file 2 for "Primary and community care service use and hospitalisation among people with dementia in England and Wales in the last three months of life: a mixed-methods secondary analysis"

**Additional File 2.** Good Reporting of Mixed Methods Study Checklist

| GRAMMS Checklist | |
| --- | --- |
| **Criteria** | **Where we have addressed these criteria in our study** |
| Describe the justification for using a mixed methods approach to the research question | In methods “Integration” section, and in Strengths & Limitations |
| Describe the design in terms of the purpose, priority and sequence of methods | In objectives, and methods “Integration” section, |
| Describe each method in terms of sampling, data collection and analysis | In methods “Study Design, Study Sample, Quantitative Analysis, and Qualitative Analysis” sections |
| Describe where integration has occurred, how it has occurred and who has participated in it | In methods “Integration” section |
| Describe any limitation of one method associated with the presence of the other method | None. |
| Describe any insights gained from mixing or integrating methods | In results “Integration” section |
