## Additional file 3 for "Primary and community care service use and hospitalisation among people with dementia in England and Wales in the last three months of life: a mixed-methods secondary analysis"

**Additional File 3.** Definitions and construction of key variables used in analysis.

| Variables | Relevant survey questions | Variable construction and definition |
| --- | --- | --- |
| **Dependent variable** | | |
| Hospital admission | Section 2 Part A Q1 | “Yes” if the decedent was reported to have had at least one overnight stay in a hospital ward or ICU in the last three months of life, or had place of death, primary location for last week of life, or primary location for last 3 months of life recorded as “hospital” |
| **Interaction term** | | |
| Residence type | Section 1 Q 17, plus Section 1 Q16 where relevant | Defined as either ‘home’ or ‘care home’ based on the answer to the question “Where did [the decedent] spend most of their last 3 months of life?”  When the answer to this question was “In hospital” we used data from the question “Before they died, or went into hospital for the last time, were they living…” to identify residence type. |
| **Independent variables (Primary and community-based care services)** | | |
| GP – in-person | Section 2 Part A Q4 | Contact with each service was “Yes” if they had reported at least one contact with the given service in the last three months of life.  Service contact data were collected by respondents indicating “Yes” or “No” and filling a free-text box with “Number of visits” for a list of eleven services.  We systematically applied the following rules to classify partial responses:  1) When respondents provided a number of visits to a service but left the Yes/No question blank, this was recoded as “Yes”.  2)) When respondents answered “Yes” to one or more services but left all other items blank, unmarked items were recoded as “No”.  3) When respondents provided a combination of “Yes” and “No” responses but left some items unmarked, these unmarked items were treated as missing data. |
| GP – by telephone |  |  |
| District or community nurse |  |  |
| Other nurse |  |  |
| Social worker |  |  |
| Physiotherapist |  |  |
| Occupational therapist |  |  |
| Dietician |  |  |
| Speech and language therapist |  |  |
| Dementia nurse | Section 2 Part A Q4 | For the item “Other nurse e.g, heart failure nurse, dementia nurse etc. (*please specify):”* when “dementia nurse” or “Alzheimer’s nurse” was specified, this was coded as “Dementia nurse”. |
| Specialist Palliative Care | Section 2 Part A Q5 | SPC in the community was “Yes” if they had reported receipt of SPC at home or in a care home (excluding SPC received in hospital). |
| **Potential confounding variables / Other covariates** | | |
| Decedent age | Section 1 Q6 | Numerical variable |
| Decedent gender | Section 1 Q7 | Categorical variable:  Male, Female, Non-binary, Prefer to self describe (open-text box), Prefer not to say.  Due to low responses in all other categories, collapsed variable into two levels – Male, Female with 1 “Prefer not to say” recoded as missing. |
| Country of residence | Section 1 Q9 | Categorical variable with 2 levels: England, Wales |
| Financial status | Section 1 Q14 | Categorical variable with five levels:  Living comfortably, Doing alright, Just about getting by, Finding it quite difficult,  Finding it very difficult.  Regrouped into 3 levels to create more equal group sizes: Living comfortably, Just about getting by, Finding it difficult |
| Living alone | Section 1 Q16, and  Section 1 Q17 | “Yes” if identified as living ‘on their own’ and not in a care home. |
| Number of comorbidities | Section 4 Q1 and Section 4 2 | Sum total of conditions/diagnoses other than dementia identified as a cause of death or comorbidity. |
| Concurrent cancer  Diagnosis | Section 4 Q1 and Section 4 Q2 | “Yes” if Cancer identified as a cause of death (Q1) or comorbidity (Q2). |
