## Additional file 4 for "Primary and community care service use and hospitalisation among people with dementia in England and Wales in the last three months of life: a mixed-methods secondary analysis"

**Additional File 4.** Sociodemographic characteristics of respondents, for surveys used in the quantitative and qualitative analyses

| **Respondent characteristic** | **Quantitative dataset** | **Qualitative dataset** |
| --- | --- | --- |
|  | **N = 339**  **n (column %)** | **N = 310**  **n (column %)** |
| Gender |  |  |
| Women | 200 (60.6) | 197 (65.0) |
| Men | 130 (39.4) | 106 (35.0) |
| Missing | 9 (2.7) | 7 (2.3) |
| Age (median (IQR)) | 64 (24 - 95) | 64 (28 - 95) |
| Missing | 6 (1.8) | 5 (1.6) |
| Gender |  |  |
| Female | 200 (60.6) | 197 (65.0) |
| Male | 130 (39.4) | 106 (35.0) |
| Missing | 9 (2.7) | 7 (2.3) |
| Ethnicity |  |  |
| White British | 326 (96.7) | 297 (96.4) |
| All other ethnic groups | 11 (3.3) | 11 (3.6) |
| Missing | 2 (0.6) | 2 (0.6) |
| Respondent's relation to decedent |  |  |
| Spouse or partner | 56 (16.5) | 54 (17.4) |
| Child | 235 (69.3) | 212 (68.4) |
| Sibling | 11 (3.2) | 9 (2.9) |
| Other | 37 (10.9) | 35 (11.3) |
| **Notes:** IQR = Interquartile range. | | |
