## Additional file 5 for "Primary and community care service use and hospitalisation among people with dementia in England and Wales in the last three months of life: a mixed-methods secondary analysis"

**Additional File 5.** Missing data and complete vs incomplete cases

**I. amount of missingness:**

| **Variable** | **missing_n** | **missing_pct** |
| --- | --- | --- |
| contact_GP_phone | 21 | 6.2 |
| contact_socwork | 17 | 5 |
| contact_DN | 15 | 4.4 |
| SPC_comm | 14 | 4.1 |
| contact_GP_f2f | 9 | 2.7 |
| Fin_cat | 9 | 2.7 |
| Nation_D | 5 | 1.5 |
| gender_d_dich | 3 | 0.9 |
| dec_age | 2 | 0.6 |
| living_alone | 2 | 0.6 |
| carehome | 2 | 0.6 |
| hospitalised | 0 | 0 |
| cm_count_cat | 0 | 0 |
| cond_cancer | 0 | 0 |

**II. compare complete (Model 2) and incomplete cases:**

| **Characteristic** | **Overall N = 339** | **Complete N = 282** | **Incomplete N = 57** |
| --- | --- | --- | --- |
| __dec_age__ (median (IQR)) | 88.0 (83.0, 93.0) | 88.0 (83.0, 93.0) | 86.0 (80.0, 92.0) |
| __Decedent gender__ |  |  |  |
| Female | 205 (61%) | 173 (61%) | 32 (59%) |
| Male | 131 (39%) | 109 (39%) | 22 (41%) |
| __In which country did the decedent live?_ |  |  |  |
| England | 184 (55%) | 160 (57%) | 24 (46%) |
| Wales | 150 (45%) | 122 (43%) | 28 (54%) |
| __Financial circumstances__ |  |  |  |
| Living comfortably | 139 (42%) | 114 (40%) | 25 (52%) |
| Doing alright | 128 (39%) | 114 (40%) | 14 (29%) |
| Just about getting by or finding it difficult | 63 (19%) | 54 (19%) | 9 (19%) |
| __Number of comorbidities__ |  |  |  |
| None | 64 (19%) | 55 (20%) | 9 (16%) |
| One | 114 (34%) | 94 (33%) | 20 (35%) |
| Two | 80 (24%) | 68 (24%) | 12 (21%) |
| Three or more | 81 (24%) | 65 (23%) | 16 (28%) |
| __Lived alone__ | 34 (10%) | 32 (11%) | 2 (3.6%) |
| __Concurrent cancer diagnosis__ | 57 (17%) | 52 (18%) | 5 (8.8%) |
| __Living at home or in care home__ |  |  |  |
| Home | 125 (37%) | 110 (39%) | 15 (27%) |
| Care home | 212 (63%) | 172 (61%) | 40 (73%) |
| __hospitalised__ | 171 (50%) | 141 (50%) | 30 (53%) |
| Notes: Cells are n (column %). IQR = interquartile range. Percentages are calculated among participants with non-missing data for each variable. | | | |
