## Additional file 6 for "Primary and community care service use and hospitalisation among people with dementia in England and Wales in the last three months of life: a mixed-methods secondary analysis"

**Additional File 6.** Sensitivity analysis restricted to decedents who spent <30 days in hospital (N=295)

|  |  | Home | | | Care home | | |
| --- | --- | --- | --- | --- | --- | --- | --- |
| **GP in-person** | N | RR | 95% CI | p | RR | 95% CI | p |
| Minimally adjusted* | 281 | 0.53 | .39, .73 | <0.001 | 0.67 | .44, 1.01 | 0.054 |
| Model 1† | 268 | 0.56 | .40, .77 | 0.001 | 0.71 | .45, 1.11 | 0.136 |
| Model 2ǂ | 243 | 0.54 | .36, .81 | 0.003 | 0.74 | .46, 1.20 | 0.217 |
| **District or community nurse** | | |  |  |  |  |  |
| Minimally adjusted* | 275 | 0.61 | .43, .85 | 0.004 | 1.08 | .74, 1.60 | 0.678 |
| Model 1† | 263 | 0.64 | .46, .88 | 0.007 | 1.04 | .71, 1.54 | 0.830 |
| Model 2ǂ | 243 | 0.70 | .46, 1.07 | 0.102 | 1.12 | .74, 1.68 | 0.596 |
| **GP telephone** | |  |  |  |  |  |  |
| Minimally adjusted* | 270 | 1.07 | .73, 1.57 | 0.740 | 1.11 | .75, 1.65 | 0.600 |
| Model 1† | 257 | 1.06 | .73,1.55 | 0.750 | 1.06 | .70, 1.60 | 0.783 |
| Model 2ǂ | 243 | 1.20 | .81, 1.80 | 0.364 | 1.12 | .72, 1.75 | 0.603 |
| **SPC** |  |  |  |  |  |  |  |
| Minimally adjusted* | 278 | 0.68 | .42, 1.11 | 0.123 | 1.11 | .75, 1.64 | 0.612 |
| Model 1† | 265 | 0.63 | .39, 1.00 | 0.052 | 1.04 | .69, 1.56 | 0.856 |
| Model 2ǂ | 243 | 0.67 | .40, 1.13 | 0.138 | 1.13 | .73, 1.75 | 0.582 |
| **Social work** | |  |  |  |  |  |  |
| Minimally adjusted* | 275 | 0.90 | .58, 1.40 | 0.646 | 0.87 | .53, 1.43 | 0.582 |
| Model 1† | 262 | 1.01 | .65, 1.55 | 0.971 | 0.79 | .45, 1.38 | 0.403 |
| Model 2ǂ | 243 | 0.97 | .63, 1.50 | 0.885 | 0.83 | .47, 1.47 | 0.524 |

Data are adjusted risk ratios (RR) and 95% confidence intervals (CI) from modified Poisson models with robust variance. Each RR represents the relative risk of hospitalisation for decedents who had contact with that care service versus the reference category of no contact with that care service. All models were fitted with a residence type by care service interaction to estimate the RR according to residence type.

* Adjusted for decedent’s age and gender.

† Adjusted for decedent’s age, gender, country of residence, financial status, living alone status, number of comorbidities, concurrent cancer diagnosis.

ǂ Adjusted for decedent's age, gender, country of residence, financial status, living alone status, number of comorbidities, concurrent cancer diagnosis, each of the other care services in the table.

GP = General practitioner, SPC = Specialist palliative care
